# Anatomic Site Determines the Prognostic Value of *TP53* Alteration in Biliary Tract Cancer

**DOI:** 10.64898/2026.12.15.26370558

**Authors:** Karly Chan, Jenny Zhao, Joyce Camila Chi, Andreana Leow, Lillian Zhi, Janet Song, Shreyas Kudrimoti, Yasmine Kamgarhaghighi, Baoxin Liang, Minggui Pan

**Affiliations:** Division of Oncology, Stanford University School of Medicine, Stanford, CA 94305, USA; Internal Medicine Residency Program, Kaiser Permanente, Santa Clara, CA 95051, USA

**Keywords:** biliary tract cancer, cholangiocarcinoma, gallbladder carcinoma, *TP53*, anatomic site, overall survival

## Abstract

To understand the site-dependent impact of *TP53* alterations in cholangiocarcinoma, we assembled 3,608 patients from 26 public genomic studies and compared *TP53*-altered with wild-type tumors within each anatomic site by Cox regression stratified by study in the 1,790 with survival data. Site dependence was fitted as a ratio of hazard ratios. Alterations were split into a seven-allele gain-of-function (GOF) set and all others (non-GOF). Both were repeated in an independent AACR Project GENIE cohort, excluding Memorial Sloan Kettering. *TP53* alterations were present in 27.1% of intrahepatic cholangiocarcinoma and 64.9% of gallbladder carcinoma but predicted survival only in intrahepatic disease (hazard ratio [HR], 1.78 [95% CI, 1.48 to 2.14]; median survival, 15.5 vs. 32.8 months for wild-type), and not in extrahepatic (1.02) or gallbladder carcinoma (0.96). For non-gain-of-function alterations, the HR was 1.98 times larger in intrahepatic than other sites [95% CI, 1.46 to 2.69] and remain significant when adjusted for other common gene alterations (KRAS, IDH1/2, and CDKN2A). These results were replicated using the 1,658 patients from Project GENIE (intrahepatic 1.74 [95% CI, 1.35 to 2.23]). There was no survival difference between GOF and non-GOF. Our study reveals that the prognostic value of *TP53* alteration in biliary tract cancer is site dependent and largely confined to intrahepatic cholangiocarcinoma.

**Statement of Significance:** *TP53* is the most frequently altered gene in biliary tract cancer, but its prognostic value remains unclear. Our study shows that *TP53* alteration predicts survival in intrahepatic cholangiocarcinoma but not extrahepatic cholangiocarcinoma or gallbladder carcinoma. Our study helps elucidate the site-dependent impact of *TP53* alterations in cholangiocarcinoma.

## Introduction

Cancers of the intrahepatic bile ducts, the extrahepatic ducts, and the gallbladder differ in their driver genes and in the treatments those genes direct. Intrahepatic tumors carry *IDH1* and *IDH2* mutations, *FGFR2* fusions, and *BAP1* and *PBRM1* alterations. Extrahepatic tumors carry *KRAS* and *SMAD4 mutations*. Gallbladder tumors carry *ERBB2* amplification and mutation (1–4). These differences then dictate the treatment: ivosidenib for *IDH1*-mutant disease, pemigatinib and futibatinib for *FGFR2* fusion-positive disease, and trastuzumab-based regimens for HER2-altered disease (5–8).

*TP53* is altered more often than any other gene in this disease, and its frequency rises steeply from the liver toward the gallbladder (1,2,9). Whether it also predicts survival remains unclear. Series confined to resected intrahepatic tumors report a strong effect, with a pooled hazard ratio near 2.8, whereas series that pool all biliary sites report a lack of effect (10–13). A recent multinational study of 513 patients treated with cisplatin, gemcitabine, and durvalumab found the association in intrahepatic tumors but not in the others, although it did not test the difference formally (13). Whether specific *TP53* variants carry distinct prognostic weight is likewise uncertain. A small set of missense alleles has long been argued to do more than inactivate p53; in laboratory models, these alleles give the mutant protein new properties, including increased invasion and metastasis in knock-in mice (14–16). We have reported that distinguishing gain-of-function from non-gain-of-function alleles carries prognostic weight in two other gastrointestinal cancers: in metastatic colorectal cancer, the survival disadvantage of right-sided over left-sided tumors appeared only in tumors with non-gain-of-function mutations (17), whereas in advanced pancreatic cancer, gain-of-function alleles were the adverse group (18). More recently, experimental work has questioned the gain-of-function idea itself (19,20).

We therefore asked whether the prognostic value of *TP53* depends on where the tumor arises and whether gain-of-function alleles play a distinct role in survival. To address this, we assembled what is, to our knowledge, the largest publicly available biliary genomic cohort with survival data, formally tested site differences with an interaction term rather than comparing separate subgroups, evaluated the seven-allele gain-of-function grouping, and sought an independent cohort to validate the findings.

## Materials and Methods

### Patients

We searched cBioPortal for every study containing biliary tract tumors and found 26 that contributed at least one qualifying sample (21–23). A sample qualified if its detailed cancer type or OncoTree code identified intrahepatic, perihilar, or extrahepatic cholangiocarcinoma, cholangiocarcinoma of unstated site, gallbladder carcinoma, or combined hepatocellular-cholangiocarcinoma (24). We excluded ampullary carcinoma, cell lines, patient-derived xenografts, and clonal hematopoiesis studies. This gave 6,785 samples.

Several institutional releases overlap, so a sample-level analysis would count the same patient, and the same death, more than once. We therefore reduced the data to one record per patient. Patients were matched across releases by an institutional identifier where one exists and by a study-qualified identifier otherwise. We pooled alteration flags across all the patient’s samples. We took the anatomic label, the contributing study, and the specimen type from one representative sample, preferring a disease-specific study over a pan-cancer release, a specific site label over an unstated one, and a primary over a metastatic specimen. The 6,785 samples became 3,608 patients, of whom 1,126 appeared in more than one release. Anatomic site was taken from the detailed cancer type or OncoTree code of the representative sample, except where a study deposits a dedicated anatomical field. One study, chol_icgc_2017, carries an ANATOMICAL_SUBTYPE annotation for all 489 of its patients, and we used it: 310 intrahepatic, 128 perihilar, 47 distal extrahepatic, and 4 unassignable. Because that study contributes both intrahepatic and extrahepatic patients with survival data, it is one of the few that permit a within-study comparison between sites.

### Classification of *TP53* alterations

A *TP53* alteration was defined as any missense, nonsense, frameshift, splice-site, translation-start, nonstop, deletion, or in-frame coding variant. We excluded p.P72R, which is the common germline polymorphism rs1042522 rather than a somatic driver; three patients carried it and two of those had no other *TP53* alteration. For the variant-level analyses, each patient contributed one row per distinct protein change.

We then split the altered patients into two mutually exclusive groups. The gain-of-function group carried at least one of the seven alleles used in our colorectal and pancreatic reports: R175H, R248Q, R248W, R249S, R273H, R273L, and R282W. The non-gain-of-function group carried any other *TP53* alteration and none of the seven. A patient with one of the seven was assigned to the gain-of-function group regardless of whatever else was present. This is the same definition, and the same residual comparator, that we used in the two earlier diseases, so the three sets of results can be read side by side.

### Other genes

Perihilar tumors are reported separately in the descriptive tables and grouped with the remaining extrahepatic tumors in the survival analyses, so that the extrahepatic group has the same composition throughout; the perihilar estimate is also given on its own, since 95 perihilar patients have survival data. *IDH1* was called on R132 substitutions and *IDH2* on R140 and R172. *KRAS* was called on codons 12, 13, 61, 117, and 146. *FGFR2* fusions were called from the structural-variant files of the 16 studies that deposit them, requiring two distinct partner genes. Copy-number calls used the discrete GISTIC output, with amplification set at 2 or more and deep deletion at −2 or less (25).

### Statistical analysis

Proportions carry Wilson 95% confidence intervals and are compared by the Fisher exact test, with Benjamini-Hochberg control of the false discovery rate within each table (26,27). We measured overall survival from the date of sequencing and analyzed it by Cox regression stratified by contributing study, so that no comparison is made across studies with different ascertainment. The two *TP53* groups were entered into the same model, each against wild-type, so the estimate for one is adjusted for the other. To ask whether a group behaves differently at different sites, we fitted a multiplicative interaction term and report it as a ratio of hazard ratios. A ratio of 2 means the alteration carries twice the hazard in intrahepatic disease than it carries elsewhere. A model stratified by study can identify such an interaction partly by comparing studies that contain only one of the two sites. We therefore repeated each ratio after restricting the data to studies contributingat least five patients to each of the two compared groups, to distinguish tumor-level differences across studies. Analyses used Python 3.11 with statsmodels. All tests are two-sided.

### External validation in AACR Project GENIE

We sought an independent test in AACR Project GENIE v20.0-public. All 289,869 sequenced samples were screened for the seven biliary OncoTree codes, which returned 3,898 samples from 3,709 patients. Memorial Sloan Kettering was then excluded in full, because the MSK series above supply 1,128 of our 1,790 patients with survival data and leaving them in would re-analyze the same patients; MSK alone accounts for 1,534 of those patients, against the 1,543 its series contribute here. Johns Hopkins was excluded for the same reason, as chol_jhu_2013 is a contributing study, although it supplies no patient with survival data to the analyses above and its removal changes no estimate below. No other contributing study corresponds to a GENIE center. Patient identifiers in GENIE are de-identified and cannot be matched to the institutional identifiers used above, so independence rests on excluding every center common to both rather than on matching patients. Samples sequenced on a panel that does not cover *TP53* were removed. The remaining 2,142 patients from fifteen centers were handled exactly as above: one record per patient, preferring a primary specimen and a specific site label; p.P72R excluded; the same seven-allele split; and overall survival measured from the date of sequencing, which is the only survival clock GENIE supports. Cox models were stratified by center, which plays the role the contributing study plays above, and every site ratio was repeated within the centers contributing at least five patients to each side. Of these patients 1,658 had usable survival data and 1,039 died.

## Results

### Characteristics of the full cohort

The 3,608 patients comprised 1,909 with intrahepatic cholangiocarcinoma (52.9%), 778 with extrahepatic cholangiocarcinoma of which 249 were perihilar (21.6%), 612 with gallbladder carcinoma (17.0%), 220 with combined hepatocellular-cholangiocarcinoma (6.1%), and 89 with cholangiocarcinoma of unstated site (2.5%) (Figure 1A, Data Supplement Table S1b). Median age was 61 years among the 805 patients in whom it was recorded, and 45.3% of the 3,457 with sex recorded were women. Survival data were available for 1,790 patients from 17 studies, among whom 1,052 deaths occurred. Median overall survival was 26.7 months. Four studies supplied 70.4% of the patients (Data Supplement Table S1a).

**Figure 1.**
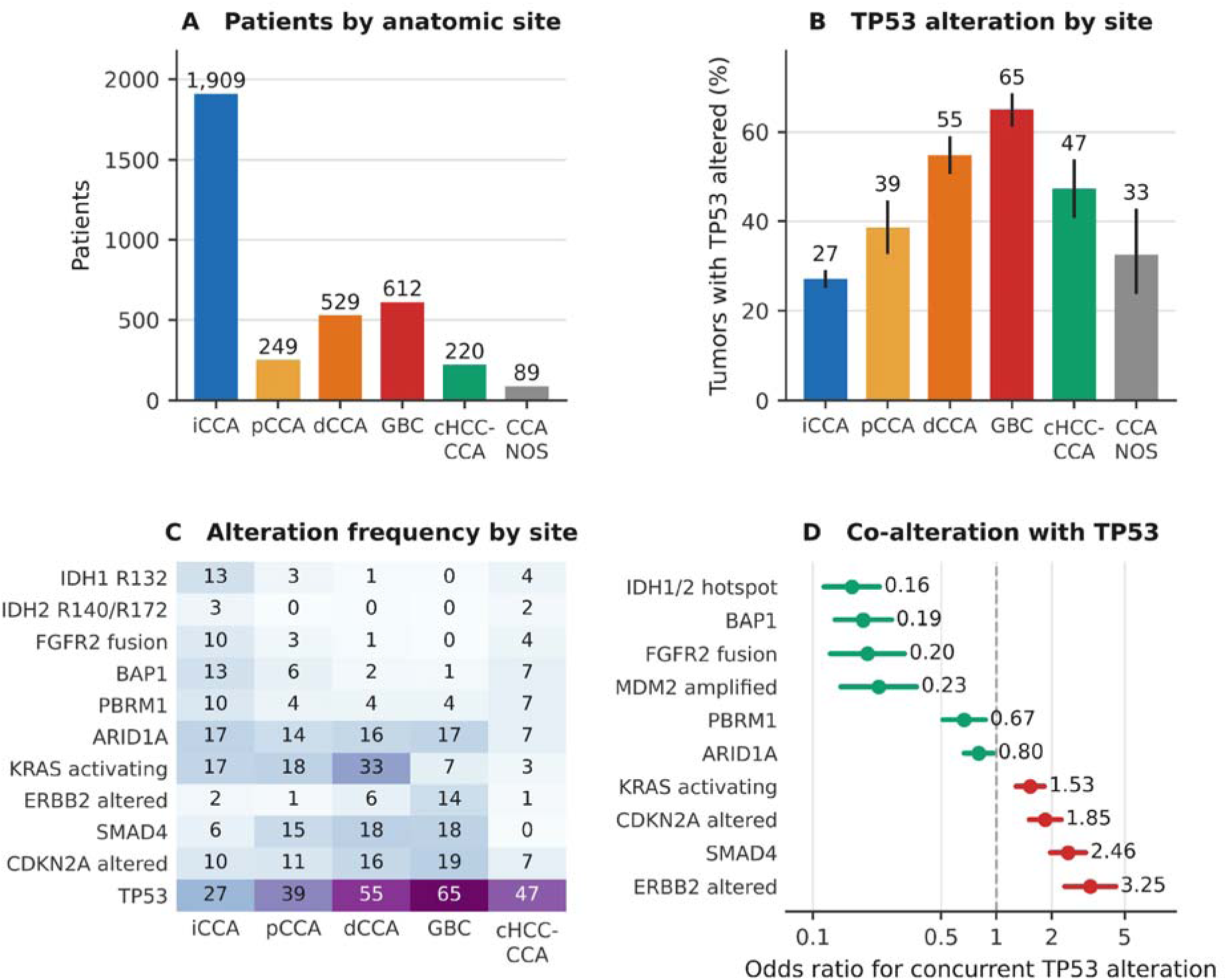
The genomic landscape by anatomic site. (A) Number of patients in each group. (B) *TP53* alteration frequency by site with Wilson 95% confidence intervals. (C) Frequency of the recurrent alterations by site; cells give the percentage within each column. Fusion frequencies, and the fusion odds ratio in (D), use the patients from studies that deposit structural variants. (D) Odds ratio for a concurrent *TP53* alteration in tumors carrying each alteration, against tumors without it. iCCA, intrahepatic cholangiocarcinoma; pCCA, perihilar; dCCA, distal extrahepatic; GBC, gallbladder carcinoma; cHCC-CCA, combined hepatocellular-cholangiocarcinoma.

### *TP53* alteration frequency by anatomic site

*TP53* was altered in 27.1% of intrahepatic tumors [95% CI, 25.1 to 29.1], 38.6% of perihilar tumors, 54.8% of distal extrahepatic tumors, and 64.9% of gallbladder tumors [95% CI, 61.0 to 68.5]. The rise is monotonic and every step is significant at q < 0.001 (Table 1, Figure 1B). Combined hepatocellular-cholangiocarcinoma sat between the extremes at 47.3%. Only 89 patients were of unstated site, too few to characterize.

**Table 1.** *TP53* alteration and overall survival by anatomic site. Percentages carry Wilson 95% confidence intervals. Hazard ratios are from Cox regression stratified by contributing study, fitted within each site. Median survival is in months. The extrahepatic row pools perihilar and distal tumors, as in the survival analyses throughout; the two are also shown separately beneath it. The intrahepatic estimate carries q < 0.001; no other estimate reaches significance.

| **Anatomic site** | **n** | ***TP53* altered (%)** | **95% CI** | **With survival data** | **Deaths** | **Median OS, *TP53* altered** | **Median OS, wild-type** | ***TP53* HR** |
|---|---|---|---|---|---|---|---|---|
| Intrahepatic | 1,909 | 27.1 | 25.1-29.1 | 1,051 | 625 | 15.5 | 32.8 | 1.78 [1.48 to 2.14] |
| Extrahepatic | 778 | 49.6 | 46.1-53.1 | 324 | 188 | 25.1 | 27.8 | 1.02 [0.76 to 1.37] |
| of which perihilar | 249 | 38.6 | 32.7-44.7 | 95 | 65 | 17.6 | 13.6 | 0.83 [0.50 to 1.38] |
| of which distal | 529 | 54.8 | 50.6-59.0 | 229 | 123 | 26.9 | 35.5 | 1.07 [0.74 to 1.56] |
| Gallbladder | 612 | 64.9 | 61.0-68.5 | 249 | 135 | 27.3 | 28.5 | 0.96 [0.68 to 1.37] |
| Combined HCC-CCA | 220 | 47.3 | 40.8-53.9 | 142 | 90 | 28.6 | 23.5 | 0.87 [0.56 to 1.33] |
| Site unstated | 89 | 32.6 | 23.7-42.9 | 24 | 14 | 10.1 | 21.1 | 1.87 [0.54 to 6.55] |

The rest of the alteration landscape reproduced the known pattern (Figure 1C). *IDH1* R132 was present in 12.7% of intrahepatic and 0.8% of extrahepatic tumors, *FGFR2* fusion in 9.7% and 0.6%, and *BAP1* in 12.7% and 1.7%. *KRAS* was more frequent in extrahepatic tumors, at 32.7% against 16.5% of intrahepatic tumors, as was *SMAD4*, at 18.3% against 5.6%, while *ERBB2* alteration was most frequent in gallbladder tumors, at 14.2% against 2.4% of intrahepatic tumors. Extrahepatic here means distal extrahepatic tumors; perihilar tumors, which are pooled with them in the survival analyses, are shown separately in Figure 1C. Across the whole cohort, *TP53* avoided the genes that define intrahepatic disease and travelled with those that define the other sites: it was depleted with *IDH1* or *IDH2* (odds ratio 0.16), *BAP1* (0.19), *FGFR2* fusion (0.20), and *MDM2* amplification (0.23), and enriched with *ERBB2* (3.25), *SMAD4* (2.46), *CDKN2A* (1.85), and *KRAS* (1.53), all q < 0.001 (Figure 1D, Data Supplement Table S2).

### *TP53* alteration and overall survival by anatomic site

Among the 1,051 intrahepatic patients with survival data, *TP53* alteration was associated with worse survival compared to the *TP53* wild-type: median overall survival (OS), 15.5 vs 32.8 months [HR, 1.78; 95% CI, 1.48 to 2.14; q < 0.001]. No association was detectable in other biliary anatomic site. The HR was 1.02 [95% CI, 0.76 to 1.37] in extrahepatic tumors, perihilar included; 0.96 [95% CI, 0.68 to 1.37] in gallbladder tumors; and 0.87 [95% CI, 0.56 to 1.33] in combined tumors (Table 1, Figure 2). In the 95 perihilar patients considered alone, the HR was 0.83 [95% CI, 0.50 to 1.38].

**Figure 2.**
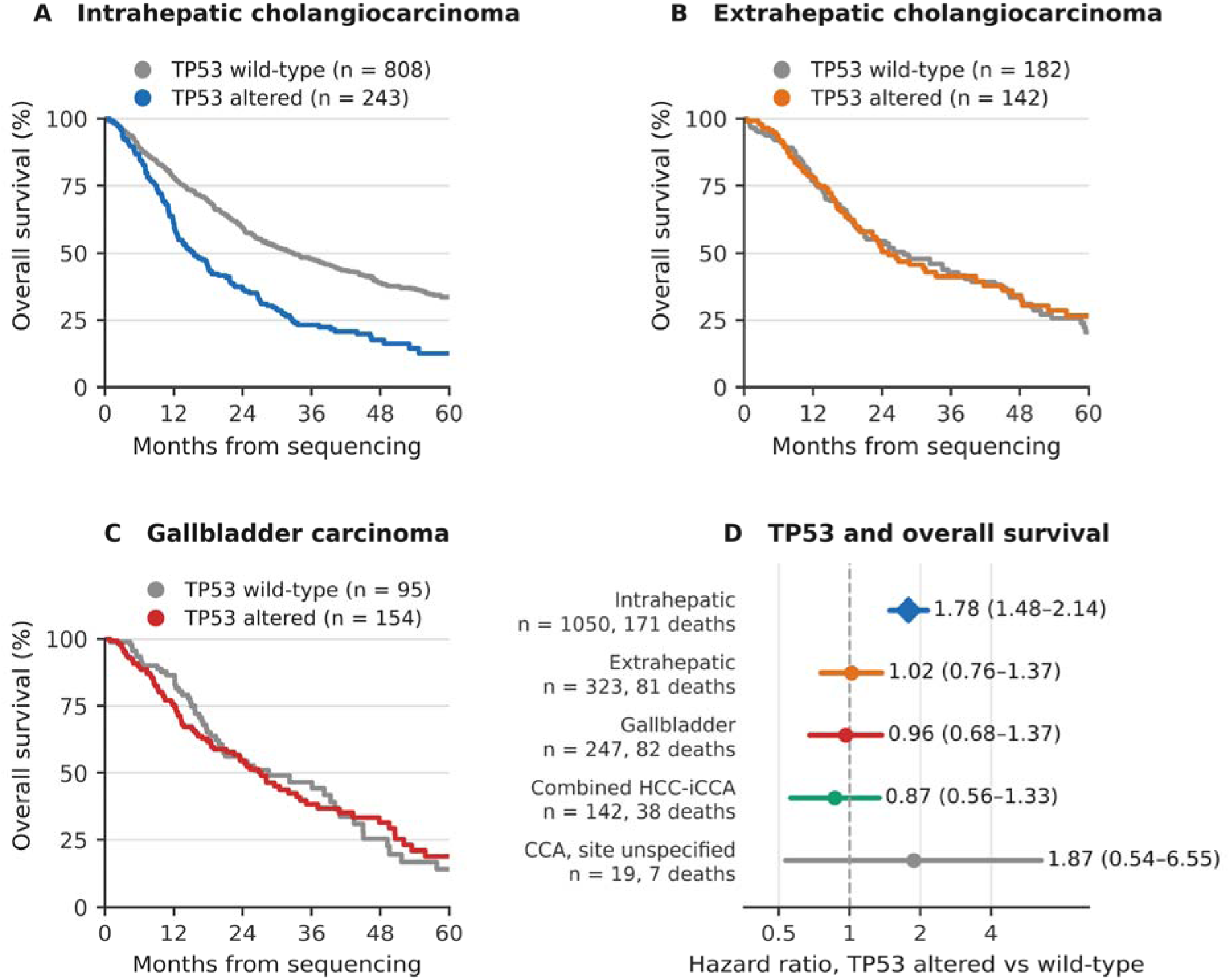
*TP53* alteration and overall survival by anatomic site. (A-C) Kaplan-Meier estimates by *TP53* status in intrahepatic cholangiocarcinoma, extrahepatic cholangiocarcinoma, and gallbladder carcinoma, censored at 60 months for display. (D) Hazard ratio for *TP53* alteration within each group, from Cox regression stratified by contributing study. The diamond marks the intrahepatic estimate. The n beside each row is the number of patients contributing to the stratified model, which excludes studies that contain only one *TP53* status and so is one to five patients smaller than the site totals in Table 1; the deaths shown are deaths among *TP53*-altered patients.

### *TP53* variant class and overall survival

We then split the altered patients into two groups. The seven gain-of-function alleles accounted for 232 of the 1,493 distinct variants, or 15.5%, and their share did not differ across sites: 16.3% of intrahepatic variants, 15.7% of extrahepatic, 12.9% of gallbladder, and 22.9% of combined tumors, none significantly different from the others (Figure 3A). The remainder of each group looked alike too. Truncating variants made up 39.6% of the non-gain-of-function variants in intrahepatic tumors, 37.3% in extrahepatic, and 41.6% in gallbladder tumors. Thus, differences in variant-class composition do not explain the site-specific survival differences.

**Figure 3.**
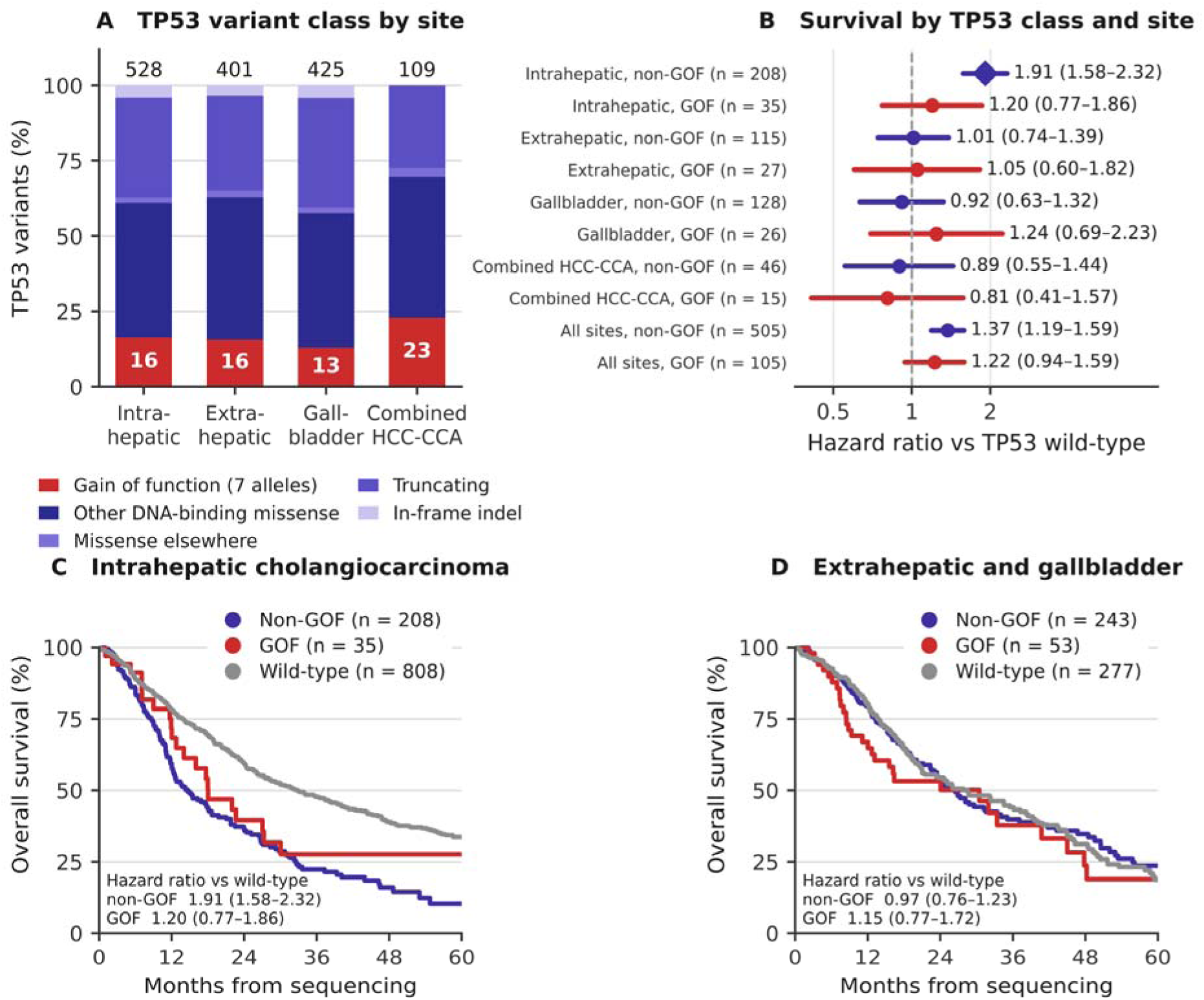
Overall survival by *TP53* variant class and anatomic site. (A) Composition of the *TP53* variants at each site; the number above each bar is the distinct variants available and the number inside the red segment is the percentage that are one of the seven gain-of-function alleles. (B) Each class against *TP53* wild-type, at each site, from a model containing both terms. The diamond marks the intrahepatic non-gain-of-function estimate. (C, D) Kaplan-Meier estimates for the three groups in intrahepatic disease and in extrahepatic and gallbladder disease combined, censored at 60 months for display. Horizontal bars are 95% confidence intervals.

Of the 610 *TP53*-altered patients with survival data, 105 carried a gain-of-function allele and 505 did not. Entering both groups in the same model against *TP53* wild-type gave a clear answer (Table 2, Figure 3B). Across all sites, the non-gain-of-function group had an HR of 1.37 [95% CI, 1.19 to 1.59; q < 0.001], and the gain-of-function group had an HR of 1.22 [95% CI, 0.94 to 1.59]. Within intrahepatic disease, the two separated sharply. The non-gain-of-function group had an HR of 1.91 [95% CI, 1.58 to 2.32; q < 0.001], with median OS of 14.7 vs 32.8 months for wild-type. The gain-of-function group had an HR of 1.20 [95% CI, 0.77 to 1.86], which was not statistically significant (Figure 3C).

**Table 2.** The two classes of *TP53* alteration against wild-type, by site. Gain of function (GOF) is the seven-allele set; non-gain of function (non-GOF) is every other *TP53* alteration. Both terms were entered in the same Cox model, stratified by contributing study, so each estimate is adjusted for the other. Median overall survival is in months. After Benjamini-Hochberg control across the eight non-gain-of-function comparisons, the intrahepatic estimate carries q < 0.001 and the all-sites estimate q < 0.001; no other estimate in the table reaches significance.

| **Site** | **Wild-type (n)** | **Non-GOF (n)** | **GOF (n)** | **Non-GOF vs wild-type** | **GOF vs wild-type** | **Median OS, wild-type** | **Median OS, non-GOF** |
|---|---|---|---|---|---|---|---|
| Intrahepatic | 808 | 208 | 35 | 1.91 [1.58 to 2.32] | 1.20 [0.77 to 1.86] | 32.8 | 14.7 |
| Extrahepatic | 182 | 115 | 27 | 1.01 [0.74 to 1.39] | 1.05 [0.60 to 1.82] | 27.8 | 25.1 |
| of which perihilar | 58 | 31 | 6 | 0.89 [0.52 to 1.50] | 0.55 [0.17 to 1.81] | 13.6 | 17.6 |
| Gallbladder | 95 | 128 | 26 | 0.92 [0.63 to 1.32] | 1.24 [0.69 to 2.23] | 28.5 | 26.8 |
| Extrahepatic or gallbladder | 277 | 243 | 53 | 0.97 [0.76 to 1.23] | 1.15 [0.77 to 1.72] | 28.5 | 26.4 |
| Combined HCC-CCA | 81 | 46 | 15 | 0.89 [0.55 to 1.44] | 0.81 [0.41 to 1.57] | 23.5 | 32.3 |
| Site unstated | 14 | 8 | 2 | 1.81 [0.50 to 6.58] | 2.38 [0.22 to 25.79] | 21.1 | 10.1 |
| All sites | 1,180 | 505 | 105 | 1.37 [1.19 to 1.59] | 1.22 [0.94 to 1.59] | 30.7 | 21.2 |

Outside the liver, neither group predicted survival. In extrahepatic and gallbladder tumors taken together, the HR was 0.97 [95% CI, 0.76 to 1.23] for the non-gain-of-function group and 1.15 [95% CI, 0.77 to 1.72] for the gain-of-function group, and the three survival curves lie on top of one another (Figure 3D). The pattern is the same in each site separately, in perihilar tumors, and in combined tumors.

### Differences between anatomic sites

For the non-gain-of-function group the ratio of hazard ratios comparing intrahepatic disease with extrahepatic and gallbladder disease combined was 1.98 [95% CI, 1.46 to 2.69], P < 0.001; that is, the alteration carried 1.98 times the hazard in intrahepatic disease that it carried at the other two sites. The corresponding ratio was 1.90 [95% CI, 1.32 to 2.74] against extrahepatic tumors alone and 2.07 [95% CI, 1.36 to 3.14] against gallbladder tumors alone. For the gain-of-function group there was no difference at all: 1.00 [95% CI, 0.56 to 1.79], P = 1.00 (Figure 4A). Four studies contribute at least five intrahepatic and at least five extrahepatic or gallbladder patients each, so the comparison above is still partly a comparison between studies. Restricted to those four studies, and to the 818 patients they supply, the ratio of HRs fell from 1.98 to 1.49 [95% CI, 0.98 to 2.27; P = 0.063; Figure 4B] and was no longer statistically significant. Within that restricted set, the non-gain-of-function hazard ratio was 1.57 [95% CI, 1.18 to 2.10] in intrahepatic disease and 1.03 [95% CI, 0.75 to 1.41] in extrahepatic disease.

**Figure 4.**
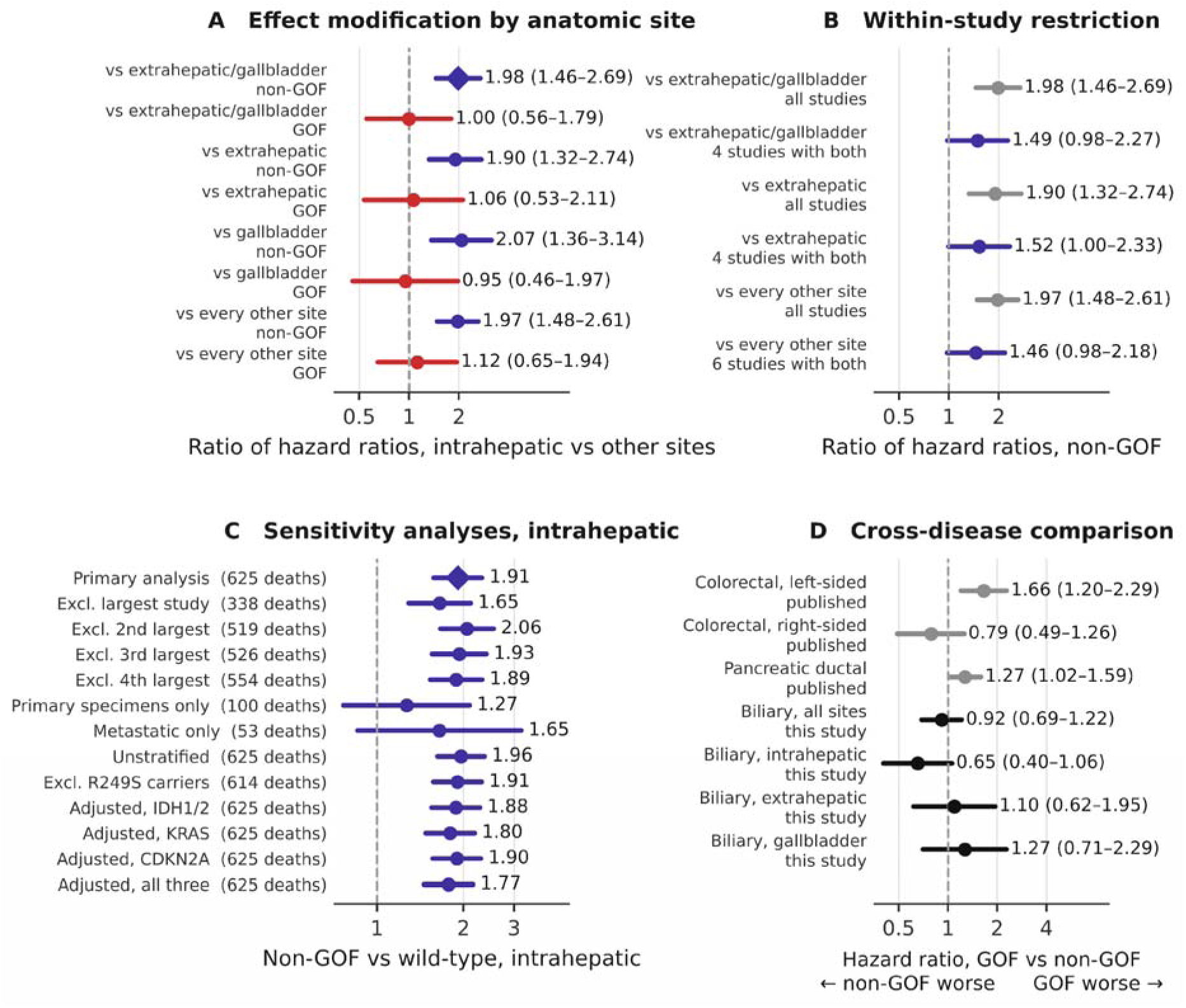
Effect modification, within-study restriction, and sensitivity analyses. (A) Ratio of hazard ratios, intrahepatic against the other sites, for each class of alteration. A value of 2 means the class carries twice the hazard in intrahepatic disease. (B) The same ratios recomputed within the studies that contribute at least five intrahepatic and at least five comparator patients each. (C) Sensitivity of the intrahepatic non-gain-of-function estimate to the exclusion of individual studies, to specimen type, to stratification, to the removal of R249S carriers, and to adjustment for the commonest co-alterations. (D) The gain-of-function against non-gain-of-function contrast in three diseases, using the identical allele definition and the identical comparator. The colorectal and pancreatic estimates are as published (17,18). Horizontal bars are 95% confidence intervals.

The intrahepatic result is a within-site comparison and does not depend on any between-study contrast (Table 3, Figure 4C). The HR was 1.65 [95% CI, 1.29 to 2.12] after excluding the largest contributing study, 2.06 [95% CI, 1.66 to 2.54] after excluding the second largest, and 1.96 in an unstratified model. Removing the 13 patients who carry R249S, the aflatoxin-associated allele that is concentrated in intrahepatic and combined tumors, did not change the estimate [HR, 1.91; 95% CI, 1.57 to 2.32]. Adjusting for *IDH1*/2, *KRAS*, and *CDKN2A* together gave an HR of 1.77 [95% CI, 1.46 to 2.16]. The one analysis that weakened it was restricted to the 253 patients whose representative specimen was a primary tumor [HR, 1.27; 95% CI, 0.77 to 2.10; 100 deaths], the smallest subset examined. Within intrahepatic disease, and in the same model containing both *TP53* classes, patients whose non-gain-of-function alterations included a truncating variant had an HR of 2.00 [95% CI, 1.50 to 2.66] vs wild-type, and those carrying no truncating variant had an HR of 1.85 [95% CI, 1.47 to 2.34].

**Table 3.** How robust is the intrahepatic non-gain-of-function estimate. Every row is the hazard ratio for non-gain-of-function alteration against *TP53* wild-type within intrahepatic cholangiocarcinoma, from a Cox model containing both *TP53* classes and stratified by contributing study except where stated.

| **Analysis** | **Patients** | **Deaths** | **Hazard ratio [95% CI]** |
|---|---|---|---|
| Primary analysis | 1,050 | 625 | 1.91 [1.58 to 2.32] |
| Excluding the largest contributing study | 638 | 338 | 1.65 [1.29 to 2.12] |
| Excluding the second largest | 790 | 519 | 2.06 [1.66 to 2.54] |
| Excluding the third largest | 882 | 526 | 1.93 [1.56 to 2.40] |
| Excluding the fourth largest | 948 | 554 | 1.89 [1.53 to 2.33] |
| Primary tumor specimens only | 253 | 100 | 1.27 [0.77 to 2.10] |
| Metastatic specimens only | 94 | 53 | 1.65 [0.86 to 3.18] |
| Unstratified model | 1,051 | 625 | 1.96 [1.62 to 2.37] |
| Excluding R249S carriers | 1,037 | 614 | 1.91 [1.57 to 2.32] |
| Adjusted for *IDH1/2* | 1,050 | 625 | 1.88 [1.55 to 2.29] |
| Adjusted for *KRAS* | 1,050 | 625 | 1.80 [1.48 to 2.19] |
| Adjusted for *CDKN2A* | 1,050 | 625 | 1.90 [1.56 to 2.30] |
| Adjusted for *IDH1/2*, *KRAS*, and *CDKN2A* | 1,050 | 625 | 1.77 [1.46 to 2.16] |

### *TP53* and overall survival by molecular class

Compared to tumors with wild-type *TP53*, *TP53* mutation carried a hazard ratio of 1.42 [95% CI, 1.19 to 1.68]. The *TP53* effect was roughly a third as large in *ERBB2*-altered disease, at a ratio of 0.36 [95% CI, 0.18 to 0.72], q = 0.020, and about two thirds as large in *KRAS*-mutant disease, at 0.62 [95% CI, 0.42 to 0.91], q = 0.037. Both survived restriction to the studies contributing at least five patients to each group, at 0.29 [95% CI, 0.14 to 0.61] and 0.59 [95% CI, 0.40 to 0.89]. *IDH1/2* status did not modify the *TP53* association. Both attenuated classes are *TP53*-rich, at 68.2% and 49.3%, so the pattern is the same one seen across the anatomic sites: *TP53* carries least information where it is commonest (Data Supplement Tables S3 to S6).

### Validation in the AACR Project GENIE cohort

In 1,658 GENIE patients from fifteen centers, none overlapping with our primary cohort, with 1,039 deaths, the anatomic result reproduced closely. *TP53* alteration was associated with an HR of 1.74 [95% CI, 1.35 to 2.23] in intrahepatic disease (vs. 1.78 in our cohort), with no significant association elsewhere: 0.95 [95% CI, 0.55 to 1.67] in extrahepatic tumors and 0.78 [95% CI, 0.53 to 1.15] in gallbladder tumors (Figure 5A). Non-gain-of-function alterations versus wild-type gave an HR of 1.68 [95% CI, 1.27 to 2.22] in intrahepatic disease. The ratio of hazard ratios comparing intrahepatic disease with extrahepatic and gallbladder disease combined was 2.07 [95% CI, 1.37 to 3.13] (vs. 1.98 in our cohort). Within the eight centers contributing at least five patients to each side, the ratio was 2.50 [95% CI, 1.60 to 3.91], compared with 1.49 [95% CI, 0.98 to 2.27] in the corresponding restricted analysis of our own cohort (Figure 5B, Data Supplement Table S9). The GENIE intrahepatic non-gain-of-function estimate held when any single center was removed, without stratification, and within primary specimens alone, ranging from 1.44 to 1.84 (Figure 5D).

**Figure 5.**
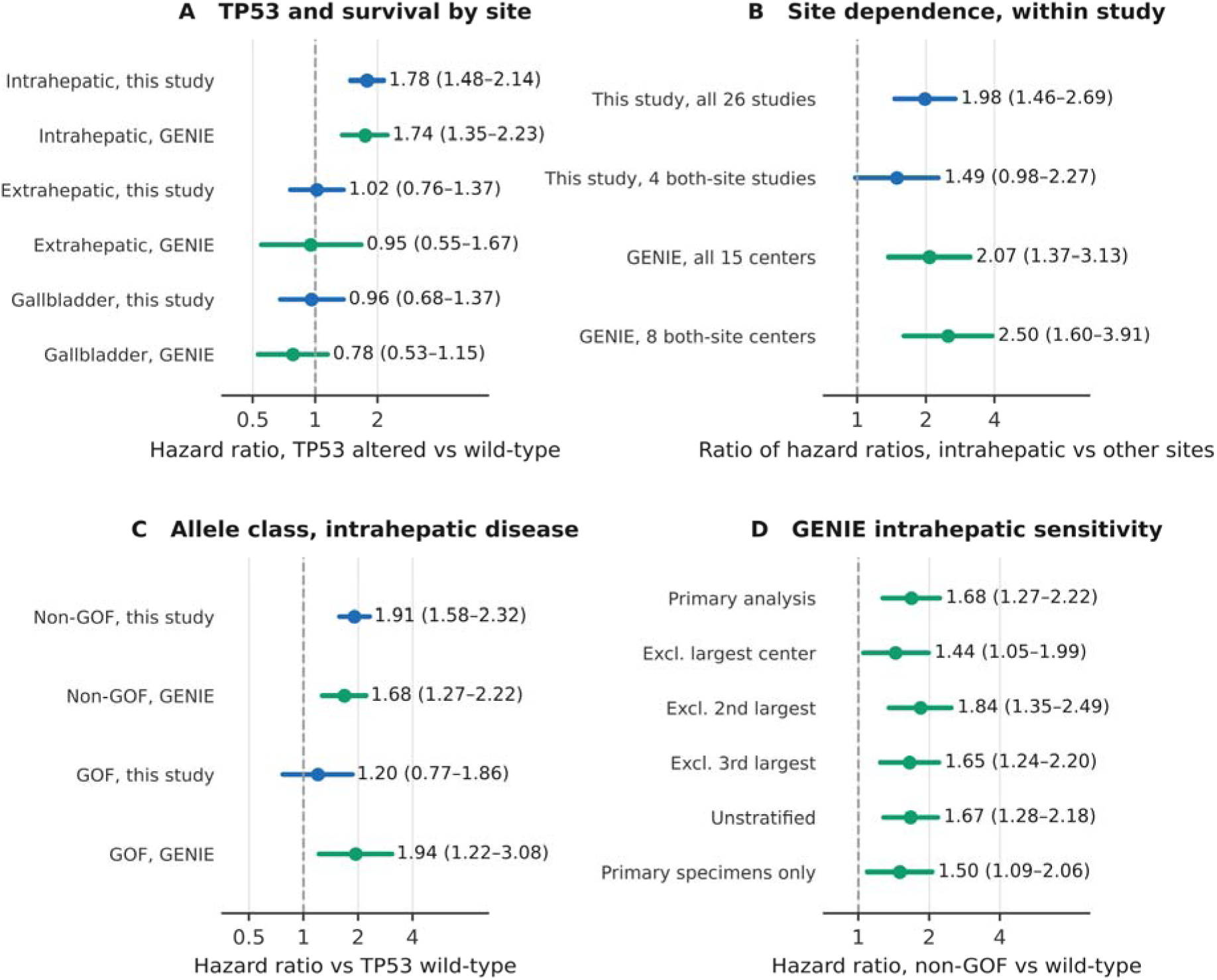
Validation in the AACR Project GENIE cohort. GENIE estimates are from 1,658 patients at fifteen centers, Memorial Sloan Kettering and Johns Hopkins excluded because they also contribute to the primary cohort. (A) Hazard ratio for *TP53* alteration against wild-type within each anatomic site, in this study and in GENIE. (B) Ratio of hazard ratios for non-gain-of-function alterations, intrahepatic against extrahepatic and gallbladder disease combined, before and after restricting to the studies, or centers, that contribute at least five patients to each side. (C) Each allele class against *TP53* wild-type within intrahepatic disease, in both cohorts; the gain-of-function estimates are the one comparison in which the two cohorts disagree. (D) Sensitivity of the GENIE intrahepatic non-gain-of-function estimate to the exclusion of individual centers, to stratification, and to specimen type. Horizontal bars are 95% confidence intervals.

*TP53* GOF and non-GOF appear not to show differential association with survival in any anatomic site. In the same patients, the seven gain-of-function alleles were associated with worse survival versus wild-type in intrahepatic disease (HR, 1.94 [95% CI, 1.22 to 3.08] vs. 1.20 in our cohort; Figure 5C). When compared directly with the non-gain-of-function class, there was no significant difference between GOF versus non-GOF in survival outcomes (Figure 4D).

## Discussion

In 3,608 patients with biliary tract cancer, of whom 1,790 had survival data, *TP53* alteration became steadily more common with distance from the liver, from 27.1% of intrahepatic tumors to 64.9% of gallbladder tumors, while its prognostic value showed the opposite pattern. It predicted survival only in intrahepatic disease, at HR = 1.78, [95% CI, 1.48 to 2.14], compared to 1.02 in extrahepatic and 0.96 in gallbladder tumors. For non-gain-of-function alterations, the hazard ratio was 1.98 times larger in intrahepatic disease than in extrahepatic and gallbladder disease combined, [95% CI, 1.46 to 2.69]. Splitting the alterations by allele class, the non-gain-of-function group carried HR = 1.91, [95% CI, 1.58 to 2.32] against wild-type in intrahepatic disease with median survival of 14.7 against 32.8 months, while the seven gain-of-function alleles carried HR = 1.20, [95% CI, 0.77 to 1.86].

Our finding of adverse prognostic value with *TP53* alterations within the intrahepatic cholangiocarcinoma was validated by a separate dataset. Within our discovery dataset, four studies contribute at least five intrahepatic and at least five other tumors each, and within them the 1.98-fold non-gain-of-function difference fell to 1.49, [95% CI, 0.98 to 2.27], P = 0.063, and was no longer statistically significant, although the non-gain-of-function estimate inside that restricted set remains 1.57, [95% CI, 1.18 to 2.10] in intrahepatic disease, which is statistically significant, compared to 1.03, [95% CI, 0.75 to 1.41] in extrahepatic disease, which was not statistically significant. In GENIE, applying the same restriction across eight centers yielded a ratio of hazard ratios of 2.50, [95% CI, 1.60 to 3.91]. Site dependence therefore held within centers in the independent GENIE cohort, where it was strongest, and remained directionally consistent within studies in the discovery cohort, where the small number of studies contributing both sites limited statistical power.

In metastatic colorectal cancer, using the same seven alleles and the same comparator, the survival disadvantage of right-sided over left-sided disease appeared only in tumors with non-gain-of-function mutations, at HR = 1.76, [95% CI, 1.30 to 2.39]; it was absent in gain-of-function tumors, at 0.92, [95% CI, 0.55 to 1.53], and in wild-type tumors, at 0.88, [95% CI, 0.60 to 1.28] (17). In advanced pancreatic cancer, the gain-of-function alleles were the adverse class outright, at 1.27, [95% CI, 1.02 to 1.59] (18). The results from our biliary carcinoma analysis are closer to those in the colorectal cancer: in both diseases the non-gain-of-function class is the one that carries anatomically patterned information. However, the gain-of-function alleles carried adverse signal only within left-sided colorectal cancer and in pancreatic cancer. Taken with a pan-cancer analysis in which only R248 and R282 were worse than nonsense mutations (28) and an ovarian series in which individual hotspots diverged in both directions (29), these data suggest that the prognostic behavior of these alleles is tissue-dependent.

Some recent studies questioned the gain-of-function model. Deleting endogenous mutant *TP53* across sixteen cell lines, mouse models, and patient-derived organoids had little effect on proliferation, drug response, or tumor growth (19); saturation mutagenesis found no gain-of-function effect for any missense variant under standard conditions (20); and hotspot allele frequencies are explained by mutational processes plus selection for loss of function and dominant-negative activity, without invoking gain of function (30,31). These findings suggest that *TP53* alterations play much more complex roles than currently understood.

That *TP53* is adverse in intrahepatic cholangiocarcinoma is itself established, with a pooled hazard ratio of 2.77 in 583 patients and 1.82 in a two-institution series of 412, so our 1.78 replicates it (10,11). The absence of an association at the other sites has also been reported, most directly in the multinational series treated uniformly with cisplatin, gemcitabine, and durvalumab (13). Why *TP53* might matter less where it is more common has one plausible explanation that our data cannot test directly. The mechanism of the prognostic signal carried by the non-GOF *TP53* alterations and restricted within intrahepatic cholangiocarcinoma is not clear. In the RAS- and receptor-tyrosine-kinase-driven neighborhood of extrahepatic and gallbladder tumors, *TP53* may be a passenger of a phenotype already established by other means, whereas in the chromatin- and metabolism-driven neighborhood of intrahepatic disease it may be one of the few events that changes the trajectory; the co-alteration structure fits this, since *TP53* travels with *SMAD4*, *CDKN2A*, and *ERBB2* and away from *IDH1*, *FGFR2* fusion, *BAP1*, and *MDM2* amplification, in agreement with a larger single-subtype survey (32).

This study has several strengths and limitations. Its size is its principal strength: to our knowledge it is the largest biliary cohort in which *TP53* and survival have been analyzed together, and it is treatment-agnostic rather than confined to one regimen. Reducing overlapping releases to one record per patient removes a duplication that would otherwise inflate both the sample and the event count, and repeating every contrast within the studies contributing at least five patients to each group is what let us separate the finding that holds from the one that does not. Against this, the contributing studies differ in ascertainment, stage, and treatment, none of which is uniformly recorded; stage and treatment are absent from the models and are the most important omissions. Age was recorded for only 805 patients. Survival was measured from sequencing rather than diagnosis, which reduces but does not remove the immortal time inherent in sequenced cohorts (33). Only 105 patients with survival data carried a gain-of-function allele and only 35 of those had intrahepatic disease, so those estimates are imprecise; the pooled comparison against non-gain of function, at 0.92, [95% CI, 0.69 to 1.22], appeared to exclude any hazard increase above 22%, but the corresponding GENIE estimate of 1.21, [95% CI, 0.93 to 1.59], indicates that this comparison was underpowered rather than informative. Anatomic site rests on the label each study deposits, and one study’s dedicated site annotation had to be read separately; other studies may carry site information we did not recover. Zygosity and allele-specific copy number were unavailable, so we could not distinguish a mutant allele retained alongside the wild-type allele from one accompanied by loss of the second copy.

In summary, the prognostic signal of *TP53* alterations is concentrated in intrahepatic cholangiocarcinoma and absent at the other biliary sites, a pattern that reproduces in an independent cohort and survives the within-center test.

## Data Availability

All data produced in the present study are available upon reasonable request to the authors

https://www.cbioportal.org/

## AUTHOR CONTRIBUTIONS

Conception and design: Minggui Pan, Collection and assembly of data: Minggui Pan, Karly Chan, Jenny Zhao, Joyce Chi, Lillian Zhi, Andreana Leow, Shreyas Kudrimoti, Janet Song. Data analysis and interpretation: Minggui Pan, Karly Chan, Jenny Zhao, Shreyas Kudrimoti, Janet Song. Manuscript writing: all authors. All other authors participated in investigation and revision. Final approval of manuscript: all authors. Accountable for all aspects of the work: all authors.

## Data Availability Statement

All primary data are public. The contributing studies, their identifiers, and the number of patients each supplies are listed in Data Supplement Table S1a. Derived tables underlying every figure and summary statistic accompany this manuscript as supplementary data files.

## Supplementary Materials

The following are available with the online version of this article: Data Supplement Table S1. S1a, the contributing studies, the patients each supplies, and the patients with survival data. S1b, cohort characteristics by anatomic site: patients, median age, sex, patients with survival data, deaths, and median overall survival. Data Supplement Table S2. Pairwise co-occurrence of *TP53* with each recurrent alteration, with Fisher exact odds ratios and Benjamini-Hochberg q values. Data Supplement Table S3. *TP53* alteration frequency by molecular class, in the whole cohort and within intrahepatic cholangiocarcinoma. Data Supplement Table S4. *TP53* alteration and overall survival by molecular class, with the ratio of hazard ratios against the class with no class-defining alteration. Data Supplement Table S5. The anatomic-site effect-modification estimates repeated after restriction to the studies contributing at least five patients to each of the two groups being compared. The corresponding restricted estimates for the molecular classes are in Data Supplement Table S4. Data Supplement Table S6. Sensitivity of the intrahepatic *TP53* hazard ratio to specimen type, contributing study, stratification, and covariate adjustment. Data Supplement Table S7. The two *TP53* classes against wild-type at every site, the formal site contrasts, and the composition of the non-gain-of-function group by site. Data Supplement Table S8. Sensitivity of the gain-of-function contrast to the definition of the allele set and to the choice of comparator, and the *TP53* variant pattern by anatomic site including the R249S distribution by contributing study. Data Supplement Table S9. External validation in AACR Project GENIE v20.0-public, with Memorial Sloan Kettering and Johns Hopkins excluded as the only centers shared with the contributing studies. S9a, each *TP53* class against wild-type by anatomic site. S9b, the site contrasts as ratios of hazard ratios, with and without restriction to the centers contributing at least five patients to both sides. S9c, sensitivity of the intrahepatic estimate. S9d, derivation of the validation cohort.

