## Supplementary Data for "Anatomic Site Determines the Prognostic Value of *TP53* Alteration in Biliary Tract Cancer"


*Values are rounded for reading: ratios and confidence bounds to two decimals, percentages to one, p and q values in scientific notation below 0.001. The accompanying workbook holds full precision.*

---

### Changes in this revision

Differences between this revision and the first analysis, and their effect on the reported numbers. Table numbers are those in force when the change was made; where a table has since been renumbered, its current number follows in parentheses.

| Item | Change | Effect |
| --- | --- | --- |
| Anatomic site | chol_icgc_2017 ANATOMICAL_SUBTYPE read for all 489 patients | 574 unstated -> 89; intrahepatic 1,599 -> 1,909; extrahepatic 603 -> 778 (perihilar 121 -> 249) |
| TP53 definition | p.P72R (rs1042522) excluded as a germline polymorphism | 3 carriers; 2 reclassified to wild-type; distinct variants 1,496 -> 1,493 |
| Study count | Text corrected to match Data Supplement Table S1 (now S1a) | 29 -> 26 |
| Intrahepatic gene-level HR | Rounding corrected (true value 1.7653 in the previous cohort) | 1.76 -> 1.77 before re-analysis; 1.78 after |
| Table 2 structure (now Table 1) | Perihilar handling corrected to match the Methods | Extrahepatic row now pools perihilar and distal (324 with survival, HR 1.02 [0.76-1.37]); the two are shown as sub-rows |
| Table 4, metastatic row (now Table 3) | Recomputed; the previously reported value did not reproduce | 1.75 [0.91-3.38] -> 1.65 [0.86-3.18] |
| Within-study restriction | chol_icgc_2017 now qualifies as a both-site study | 3 studies / 551 patients -> 4 studies / 818 patients; ratio 1.26 [0.72-2.19] -> 1.49 [0.98-2.27] |
| Perihilar survival | Now analysable on its own | 12 patients with survival -> 95 |
| Table 1, cohort characteristics | Moved from the manuscript to Data Supplement Table S1b; the former S1 is now S1a | Display items fall from 9 to 8; no value changes |

### **Data Supplement Table S1a** · Contributing studies

The contributing studies, the patients each supplies, and the patients with survival data.

| study | patients | with_OS | deaths | pct |
| --- | --- | --- | --- | --- |
| pan_origimed_2020 | 1152 | 0 | 0 | 31.9 |
| chol_icgc_2017 | 489 | 267 | 169 | 13.6 |
| hcc_msk_2024 | 487 | 487 | 216 | 13.5 |
| ihch_msk_2021 | 412 | 412 | 287 | 11.4 |
| gbc_mskcc_2022 | 229 | 226 | 124 | 6.3 |
| hccihch_pku_2019 | 121 | 91 | 67 | 3.4 |
| msk_ctdna_vte_2024 | 106 | 0 | 0 | 2.9 |
| ihch_mskcc_2020 | 105 | 15 | 10 | 2.9 |
| ihch_smmu_2014 | 103 | 102 | 71 | 2.9 |
| chol_msk_2018 | 75 | 75 | 58 | 2.1 |
| gbc_msk_2018 | 62 | 3 | 3 | 1.7 |
| msk_impact_50k_2026 | 53 | 42 | 13 | 1.5 |
| chol_jhu_2013 | 40 | 0 | 0 | 1.1 |
| chol_tcga_pan_can_atlas_2018 | 36 | 36 | 18 | 1.0 |
| gbc_shanghai_2014 | 32 | 0 | 0 | 0.9 |
| metastatic_solid_tumors_mich_2017 | 24 | 0 | 0 | 0.7 |
| chol_nccs_2013 | 15 | 0 | 0 | 0.4 |
| chol_tcga | 15 | 12 | 4 | 0.4 |
| msk_access_2021 | 12 | 0 | 0 | 0.3 |
| chol_nus_2012 | 8 | 8 | 7 | 0.2 |
| lihc_tcga | 8 | 8 | 2 | 0.2 |
| ihch_ismms_2015 | 8 | 0 | 0 | 0.2 |
| summit_2018 | 8 | 0 | 0 | 0.2 |
| biliary_tract_summit_2022 | 6 | 4 | 3 | 0.2 |
| msk_impact_2017 | 1 | 1 | 0 | 0.0 |
| msk_met_2021 | 1 | 1 | 0 | 0.0 |

### **Data Supplement Table S1b** · Cohort characteristics

Cohort characteristics by anatomic site: patients, median age, sex, patients with survival data, deaths, and median overall survival. Patients are counted once each after collapse across overlapping releases of the same institutional cohort. Age was recorded for 805 patients and sex for 3,457, and those columns are computed on those subsets. Median overall survival is the Kaplan-Meier estimate, measured from the date of sequencing.

| Anatomic site | Patients | % of cohort | Median age | Female (%) | With survival data | Deaths | Median OS (months) |
|---|---|---|---|---|---|---|---|
| Intrahepatic cholangiocarcinoma | 1,909 | 52.9 | 62 | 45.0 | 1,051 | 625 | 27.0 |
| Extrahepatic cholangiocarcinoma | 778 | 21.6 | 58 | 37.8 | 324 | 188 | 26.1 |
| of which perihilar | 249 | 6.9 | 66 | 34.1 | 95 | 65 | 15.8 |
| of which distal | 529 | 14.7 | 55 | 39.5 | 229 | 123 | 33.4 |
| Gallbladder carcinoma | 612 | 17.0 | 61.5 | 64.0 | 249 | 135 | 27.3 |
| Combined HCC-cholangiocarcinoma | 220 | 6.1 | 53 | 23.6 | 142 | 90 | 26.2 |
| Cholangiocarcinoma, site unstated | 89 | 2.5 | 62.5 | 42.0 | 24 | 14 | 10.6 |
| All patients | 3,608 | 100 | 61 | 45.3 | 1,790 | 1,052 | 26.7 |

### **Data Supplement Table S2** · Co-occurrence with TP53

Pairwise co-occurrence of TP53 with each recurrent alteration, with Fisher exact odds ratios and Benjamini-Hochberg q values.

| alteration | n_with_alteration | pct_TP53_if_altered | pct_TP53_if_not | OR | lo | hi | p | q |
|---|---|---|---|---|---|---|---|---|
| IDH1/2 hotspot | 341 | 10.9 | 42.7 | 0.16 | 0.12 | 0.23 | 5.5e-35 | 6.6e-34 |
| FGFR2 fusion | 157 | 13.4 | 43.7 | 0.2 | 0.12 | 0.32 | 1.6e-15 | 4.9e-15 |
| BAP1 | 298 | 12.1 | 42.2 | 0.19 | 0.13 | 0.27 | 1.1e-27 | 6.7e-27 |
| MDM2 amplified | 147 | 13.6 | 40.8 | 0.23 | 0.14 | 0.37 | 2.8e-12 | 5.6e-12 |
| PBRM1 | 270 | 31.1 | 40.4 | 0.67 | 0.51 | 0.87 | 0.003 | 0.003 |
| ARID1A | 583 | 35.3 | 40.6 | 0.8 | 0.67 | 0.96 | 0.018 | 0.018 |
| KRAS activating | 595 | 48.4 | 38.0 | 1.53 | 1.28 | 1.83 | 2.8e-6 | 4.2e-6 |
| CDKN2A altered | 444 | 52.9 | 37.9 | 1.85 | 1.51 | 2.25 | 2.1e-9 | 3.7e-9 |
| SMAD4 | 359 | 59.6 | 37.5 | 2.46 | 1.97 | 3.07 | 1.3e-15 | 4.9e-15 |
| ERBB2 altered | 178 | 66.9 | 38.3 | 3.25 | 2.36 | 4.47 | 7.5e-14 | 1.8e-13 |
| MYC amplified | 85 | 61.2 | 39.2 | 2.44 | 1.57 | 3.8 | 6.9e-5 | 9.1e-5 |
| CCND1 amplified | 89 | 56.2 | 39.3 | 1.98 | 1.3 | 3.03 | 0.002 | 0.002 |

### **Data Supplement Table S3** · TP53 by molecular class

TP53 alteration frequency by molecular class, in the whole cohort and within intrahepatic cholangiocarcinoma.

| cohort | molecular_class | n | TP53_altered | pct | ci_lo | ci_hi |
|---|---|---|---|---|---|---|
| Whole cohort | IDH1/2 mutant | 341 | 37 | 10.9 | 7.98 | 14.6 |
| Whole cohort | No class-defining alteration | 2255 | 926 | 41.1 | 39.05 | 43.11 |
| Whole cohort | KRAS mutant | 554 | 273 | 49.3 | 45.13 | 53.43 |
| Whole cohort | ERBB2 altered | 170 | 116 | 68.2 | 60.9 | 74.76 |
| Whole cohort | FGFR2 fusion | 156 | 21 | 13.5 | 8.98 | 19.7 |
| Whole cohort | MMR/POLE | 97 | 51 | 52.6 | 42.73 | 62.23 |
| Whole cohort | BRAF V600E | 35 | 9 | 25.7 | 14.16 | 42.07 |
| Intrahepatic | IDH1/2 mutant | 304 | 34 | 11.2 | 8.11 | 15.22 |
| Intrahepatic | No class-defining alteration | 1069 | 293 | 27.4 | 24.82 | 30.16 |
| Intrahepatic | KRAS mutant | 287 | 130 | 45.3 | 39.64 | 51.08 |
| Intrahepatic | ERBB2 altered | 37 | 16 | 43.2 | 28.67 | 59.09 |
| Intrahepatic | FGFR2 fusion | 139 | 19 | 13.7 | 8.93 | 20.36 |
| Intrahepatic | BRAF V600E | 30 | 5 | 16.7 | 7.34 | 33.56 |
| Intrahepatic | MMR/POLE | 43 | 20 | 46.5 | 32.51 | 61.08 |

### **Data Supplement Table S4** · Class survival and interact

TP53 alteration and overall survival by molecular class, with the ratio of hazard ratios against the class with no class-defining alteration.

| molecular_class | n | deaths | ratio | lo | hi | p | n_restricted | ratio_restricted | r_lo | r_hi | r_p | q |
|---|---|---|---|---|---|---|---|---|---|---|---|---|
| IDH1/2 mutant | 1343 | 787 | 1.13 | 0.62 | 2.07 | 0.681 | 1137 | 1.13 | 0.61 | 2.07 | 0.702 | 0.819 |
| FGFR2 fusion | 1208 | 707 | 1.42 | 0.67 | 3.01 | 0.356 | 605 | 1.05 | 0.45 | 2.47 | 0.908 | 0.594 |
| ERBB2 altered | 1185 | 697 | 0.36 | 0.18 | 0.72 | 0.004 | 901 | 0.29 | 0.14 | 0.61 | 0.001 | 0.020 |
| MMR/POLE | 1145 | 680 | 1.11 | 0.47 | 2.62 | 0.819 | 864 | 1.26 | 0.45 | 3.55 | 0.659 | 0.819 |
| KRAS mutant | 1309 | 796 | 0.62 | 0.42 | 0.91 | 0.015 | 1165 | 0.59 | 0.4 | 0.89 | 0.011 | 0.037 |
| No class-defining alteration (TP53 v WT) | 1107 | 657 | 1.42 | 1.19 | 1.68 | 7.6e-5 | | | | | | |

### **Data Supplement Table S5** · Within-study restriction

The anatomic-site effect-modification estimates repeated after restriction to the studies contributing at least five patients to each of the two groups being compared.

| comparison | class | n_all | ratio_all | lo | hi | p | n_studies_both | n_restricted | ratio_restricted | r_lo | r_hi | r_p |
|---|---|---|---|---|---|---|---|---|---|---|---|---|
| vs extrahepatic or gallbladder | non-GOF | 1622 | 1.98 | 1.46 | 2.69 | 1.2e-5 | 4 | 818 | 1.49 | 0.98 | 2.27 | 0.063 |
| vs extrahepatic or gallbladder | GOF | 1622 | 1 | 0.56 | 1.79 | 0.998 | 4 | 818 | 0.92 | 0.38 | 2.2 | 0.846 |
| vs extrahepatic | non-GOF | 1373 | 1.9 | 1.32 | 2.74 | 5.4e-4 | 4 | 801 | 1.52 | 1 | 2.33 | 0.052 |
| vs extrahepatic | GOF | 1373 | 1.06 | 0.53 | 2.11 | 0.862 | 4 | 801 | 0.95 | 0.4 | 2.29 | 0.912 |
| vs gallbladder | non-GOF | 1299 | 2.07 | 1.36 | 3.14 | 6.5e-4 | 1 | 275 | | | | |
| vs gallbladder | GOF | 1299 | 0.95 | 0.46 | 1.97 | 0.888 | 1 | 275 | | | | |
| vs every other site | non-GOF | 1788 | 1.97 | 1.48 | 2.61 | 3.0e-6 | 6 | 919 | 1.46 | 0.98 | 2.18 | 0.064 |
| vs every other site | GOF | 1788 | 1.12 | 0.65 | 1.94 | 0.684 | 6 | 919 | 0.91 | 0.39 | 2.15 | 0.834 |

### **Data Supplement Table S6** · Intrahepatic robustness

Sensitivity of the intrahepatic TP53 hazard ratio to specimen type, contributing study, stratification, and covariate adjustment.

| model | n | deaths | nonGOF_HR | lo | hi | p |
|---|---|---|---|---|---|---|
| Primary analysis | 1050 | 625 | 1.91 | 1.58 | 2.32 | 5.3e-11 |
| Excluding ihch_msk_2021 | 638 | 338 | 1.65 | 1.29 | 2.12 | 7.1e-5 |
| Excluding hcc_msk_2024 | 790 | 519 | 2.06 | 1.66 | 2.54 | 2.6e-11 |
| Excluding chol_icgc_2017 | 882 | 526 | 1.93 | 1.56 | 2.4 | 2.5e-9 |
| Excluding ihch_smmu_2014 | 948 | 554 | 1.89 | 1.53 | 2.33 | 2.6e-9 |
| Primary tumor specimens only | 253 | 100 | 1.27 | 0.77 | 2.1 | 0.357 |
| Metastatic specimens only | 94 | 53 | 1.65 | 0.86 | 3.18 | 0.134 |
| Unstratified | 1051 | 625 | 1.96 | 1.62 | 2.37 | 2.3e-12 |
| Excluding R249S carriers | 1037 | 614 | 1.91 | 1.57 | 2.32 | 6.4e-11 |
| Adjusted for IDH1/2 | 1050 | 625 | 1.88 | 1.55 | 2.29 | 2.1e-10 |
| Adjusted for KRAS | 1050 | 625 | 1.8 | 1.48 | 2.19 | 3.9e-9 |
| Adjusted for CDKN2A | 1050 | 625 | 1.9 | 1.56 | 2.3 | 8.1e-11 |
| Adjusted for all three | 1050 | 625 | 1.77 | 1.46 | 2.16 | 1.0e-8 |

### **Data Supplement Table S7** · Class vs wild-type by site

The two TP53 classes against wild-type at every site, the formal site contrasts, and the composition of the non-gain-of-function group by site.

| site | WT | nonGOF | GOF | nonGOF_HR | lo | hi | p | GOF_HR | g_lo | g_hi | g_p |
|---|---|---|---|---|---|---|---|---|---|---|---|
| Intrahepatic | 808 | 208 | 35 | 1.91 | 1.58 | 2.32 | 5.3e-11 | 1.2 | 0.77 | 1.86 | 0.425 |
| Extrahepatic (incl perihilar) | 182 | 115 | 27 | 1.01 | 0.74 | 1.39 | 0.930 | 1.05 | 0.6 | 1.82 | 0.867 |
| Perihilar | 58 | 31 | 6 | 0.89 | 0.52 | 1.5 | 0.653 | 0.55 | 0.17 | 1.81 | 0.328 |
| Extrahepatic, distal | 124 | 84 | 21 | 1.03 | 0.69 | 1.54 | 0.895 | 1.28 | 0.67 | 2.42 | 0.455 |
| Gallbladder | 95 | 128 | 26 | 0.92 | 0.63 | 1.32 | 0.638 | 1.24 | 0.69 | 2.23 | 0.464 |
| Combined HCC-CCA | 81 | 46 | 15 | 0.89 | 0.55 | 1.44 | 0.647 | 0.81 | 0.41 | 1.57 | 0.526 |
| Site unstated | 14 | 8 | 2 | 1.81 | 0.5 | 6.58 | 0.367 | 2.38 | 0.22 | 25.79 | 0.477 |
| All sites | 1180 | 505 | 105 | 1.37 | 1.19 | 1.59 | 1.8e-5 | 1.22 | 0.94 | 1.59 | 0.133 |

### **Data Supplement Table S8** · GOF definition sensitivity

Sensitivity of the gain-of-function contrast to the definition of the allele set and to the choice of comparator.

| GOF definition | cohort | n_GOF | GOF_HR | lo | hi | p | nonGOF_HR | n_lo | n_hi | n_p |
|---|---|---|---|---|---|---|---|---|---|---|
| 7-allele set | all sites | 105 | 1.22 | 0.94 | 1.59 | 0.133 | 1.37 | 1.19 | 1.59 | 1.8e-5 |
| 7-allele set | intrahepatic | 35 | 1.2 | 0.77 | 1.86 | 0.425 | 1.91 | 1.58 | 2.32 | 5.3e-11 |
| R175H/R248/R273 only | all sites | 68 | 1.27 | 0.92 | 1.76 | 0.144 | 1.35 | 1.18 | 1.56 | 2.8e-5 |
| R175H/R248/R273 only | intrahepatic | 19 | 0.98 | 0.52 | 1.86 | 0.953 | 1.88 | 1.55 | 2.27 | 7.1e-11 |
| DNA-contact only | all sites | 50 | 1.41 | 0.97 | 2.05 | 0.074 | 1.34 | 1.16 | 1.54 | 4.5e-5 |
| DNA-contact only | intrahepatic | 14 | 1.81 | 0.93 | 3.55 | 0.082 | 1.78 | 1.47 | 2.15 | 1.9e-9 |
| Conformational only | all sites | 55 | 1.1 | 0.77 | 1.55 | 0.606 | 1.38 | 1.2 | 1.59 | 9.1e-6 |
| Conformational only | intrahepatic | 21 | 0.97 | 0.55 | 1.7 | 0.903 | 1.91 | 1.58 | 2.31 | 2.7e-11 |

### **Data Supplement Table S8b** · R249S by site and study

The R249S distribution by contributing study and anatomic site.

| study | anat | n |
|---|---|---|
| chol_icgc_2017 | Intrahepatic | 2 |
| gbc_mskcc_2022 | Gallbladder | 1 |
| hcc_msk_2024 | Combined HCC-iCCA | 1 |
| hcc_msk_2024 | Extrahepatic | 2 |
| hcc_msk_2024 | Intrahepatic | 1 |
| hccihch_pku_2019 | Combined HCC-iCCA | 15 |
| ihch_msk_2021 | Intrahepatic | 1 |
| ihch_smmu_2014 | Intrahepatic | 10 |
| pan_origimed_2020 | Combined HCC-iCCA | 5 |
| pan_origimed_2020 | Extrahepatic | 3 |
| pan_origimed_2020 | Gallbladder | 2 |
| pan_origimed_2020 | Intrahepatic | 14 |

### **Data Supplement Table S9a** · GENIE class by site

External validation in AACR Project GENIE v20.0-public, with Memorial Sloan Kettering and Johns Hopkins excluded as the only centers shared with the contributing studies. Each class of TP53 alteration against wild-type, by anatomic site.

| site | n | deaths | WT | nonGOF | GOF | TP53_HR | lo | hi | p | q | nonGOF_HR | n_lo | n_hi | n_p | n_q | GOF_HR | g_lo | g_hi | g_p | g_q | medOS_WT | medOS_nonGOF | medOS_GOF |
|---|---|---|---|---|---|---|---|---|---|---|---|---|---|---|---|---|---|---|---|---|---|---|---|
| Intrahepatic | 578 | 336 | 439 | 115 | 24 | 1.74 | 1.35 | 2.23 | 1.7e-5 | 4.0e-5 | 1.68 | 1.27 | 2.22 | 2.5e-4 | 5.8e-4 | 1.94 | 1.22 | 3.08 | 0.005 | 0.012 | 16.92 | 10.45 | 7.69 |
| Extrahepatic | 131 | 73 | 61 | 57 | 13 | 0.95 | 0.55 | 1.67 | 0.866 | 0.866 | 0.91 | 0.51 | 1.64 | 0.763 | 0.763 | 1.16 | 0.47 | 2.82 | 0.750 | 0.890 | 14.29 | 14.52 | 16.36 |
| Gallbladder | 167 | 124 | 63 | 89 | 15 | 0.78 | 0.53 | 1.15 | 0.208 | 0.364 | 0.78 | 0.53 | 1.16 | 0.227 | 0.396 | 0.75 | 0.36 | 1.56 | 0.447 | 0.782 | 10.05 | 10.12 | 24.64 |
| Combined HCC-iCCA | 42 | 25 | 26 | 13 | 3 | 1.3 | 0.48 | 3.5 | 0.603 | 0.703 | 1.33 | 0.48 | 3.63 | 0.583 | 0.681 | 1.14 | 0.18 | 7.06 | 0.890 | 0.890 | 8.11 | 10.05 | 7.75 |
| Cholangiocarcinoma NOS | 740 | 481 | 461 | 244 | 35 | 1.62 | 1.34 | 1.96 | 4.9e-7 | 1.7e-6 | 1.58 | 1.3 | 1.92 | 4.9e-6 | 1.7e-5 | 1.96 | 1.29 | 2.98 | 0.002 | 0.005 | 18.5 | 11.6 | 9.43 |
| All sites | 1658 | 1039 | 1050 | 518 | 90 | 1.46 | 1.28 | 1.65 | 7.1e-9 | 5.0e-8 | 1.42 | 1.24 | 1.62 | 3.7e-7 | 2.6e-6 | 1.68 | 1.3 | 2.17 | 6.2e-5 | 4.4e-4 | 16.23 | 11.33 | 9.76 |
| Extrahepatic or gallbladder | 298 | 197 | 124 | 146 | 28 | 0.85 | 0.63 | 1.16 | 0.310 | 0.433 | 0.84 | 0.61 | 1.16 | 0.283 | 0.396 | 0.93 | 0.54 | 1.58 | 0.775 | 0.890 | 11.01 | 11.6 | 16.36 |

### **Data Supplement Table S9b** · GENIE site contrasts

The anatomic-site contrasts in the same cohort, as ratios of hazard ratios, each repeated after restriction to the centers contributing at least five patients to both sides of the comparison.

| comparison | n_all | ratio_all | lo | hi | p | gof_ratio_all | g_lo | g_hi | g_p | centers_with_both | n_restricted | ratio_restricted | r_lo | r_hi | r_p |
|---|---|---|---|---|---|---|---|---|---|---|---|---|---|---|---|
| vs extrahepatic or gallbladder | 876 | 2.07 | 1.37 | 3.13 | 6.0e-4 | 2.32 | 1.16 | 4.63 | 0.017 | 8 | 753 | 2.5 | 1.6 | 3.91 | 5.7e-5 |
| vs extrahepatic | 709 | 1.9 | 1.05 | 3.44 | 0.034 | 1.59 | 0.64 | 3.98 | 0.320 | 8 | 600 | 2.34 | 1.25 | 4.38 | 0.008 |
| vs gallbladder | 745 | 2.35 | 1.46 | 3.79 | 4.4e-4 | 3.24 | 1.4 | 7.49 | 0.006 | 5 | 510 | 2.93 | 1.72 | 4.98 | 7.4e-5 |
| vs every other site | 1658 | 1.24 | 0.9 | 1.69 | 0.184 | 1.23 | 0.71 | 2.14 | 0.451 | 10 | 1572 | 1.28 | 0.93 | 1.76 | 0.134 |

### **Data Supplement Table S9c** · GENIE intrahepatic sens

Sensitivity of the intrahepatic estimate in the validation cohort to the exclusion of individual centers, to stratification, and to restriction to primary specimens.

| model | n | deaths | nonGOF_HR | n_lo | n_hi | n_p | GOF_HR | g_lo | g_hi | g_p |
|---|---|---|---|---|---|---|---|---|---|---|
| Primary analysis | 576 | 336 | 1.68 | 1.27 | 2.22 | 2.5e-4 | 1.94 | 1.22 | 3.08 | 0.005 |
| Excluding DFCI | 429 | 237 | 1.44 | 1.05 | 1.99 | 0.025 | 1.69 | 0.96 | 2.99 | 0.071 |
| Excluding DUKE | 497 | 284 | 1.84 | 1.35 | 2.49 | 9.0e-5 | 2.08 | 1.27 | 3.39 | 0.003 |
| Excluding COLU | 508 | 323 | 1.65 | 1.24 | 2.2 | 5.7e-4 | 1.84 | 1.13 | 2.99 | 0.014 |
| Unstratified | 578 | 336 | 1.67 | 1.28 | 2.18 | 1.7e-4 | 2.02 | 1.29 | 3.15 | 0.002 |
| Primary specimens only | 457 | 264 | 1.5 | 1.09 | 2.06 | 0.013 | 1.92 | 1.19 | 3.11 | 0.008 |

### **Data Supplement Table S9d** · GENIE cohort derivation

Derivation of the validation cohort, from the full release to the patients analysed.

| step | value |
|---|---|
| Release | AACR Project GENIE v20.0-public, imported 2026-07-23 |
| Samples screened in the release | 289869 |
| Biliary samples (7 OncoTree codes) | 3898 |
| Centers contributing biliary samples | 19 |
| Centers excluded as shared with the primary cohort | JHU, MSK |
| Samples removed for that overlap | 1669 |
| Samples on a panel not covering TP53 | 13 |
| Patients after one record each | 2142 |
| TP53 mutation rows retrieved | 1408 |
| p.P72R rows excluded | 4 |
| Patients without usable survival | 154 |
| Patients analysed | 1658 |
| Deaths | 1039 |
| Survival measured from | date of sequencing |
| Cox stratification | contributing center |
